# Assessment of serum 25-hydroxyvitamin D levels, body mass index and central obesity markers among Tuberculosis patients in Sri Lanka: A comparative cross-sectional study

**DOI:** 10.64898/2026.12.04.26369647

**Authors:** GRNN Waidyarathna, DK Ranasinghe, NMAI Nikalansooriya, DD Senavirathna, DGP Kawyangana, A Kodippili, MA Balasuriya, TMYR Ilangaratne, GDHM Gunasekara, NLA Dissanayake, TI Withanawasam, S Wevita, GBL Samarasekara, D Govindapala, CS Lindestam Arlehamn, B Peters, SAV Moorthy, AD De Silva

## Abstract

Prior evidence suggests that serum 25-hydroxyvitamin D [25(OH) D] may play a role in immune regulation and has been investigated for its potential relevance to tuberculosis (TB), although clinical findings remain inconsistent. TB remains a major public health challenge in Sri Lanka, where vitamin D status and adiposity may influence disease susceptibility and outcomes. This comparative cross-sectional study assessed serum 25(OH) D, body mass index (BMI), and central obesity markers such as waist-to-hip ratio (WHR) among adults with and without TB disease. A total of 115 participants comprising 94 adults with confirmed TB disease and 21 adults without TB disease, were recruited from four healthcare facilities and one university in Sri Lanka. Height, weight, waist circumference, and hip circumference were measured, and BMI and WHR were calculated. Serum 25(OH) D concentrations were measured and differences and associations were assessed statistically. Among participants with TB disease, serum 25(OH) D concentrations were deficient in 21 participants (22.3%), 28 (29.8%) were insufficient, and 45 (47.8%) were sufficient, compared with 10 (47.6%), 9 (42.9%), and 2 (9.5%), respectively among participants without TB disease. Median serum 25(OH) D concentrations were significantly higher in patients with TB disease (28.7 ng/mL, IQR: 20.38-35.98) compared to the non-TB group (20.2 ng/mL, IQR: 15.40-22.70), p < 0.001. Patients with TB disease had significantly lower BMI (20.4 ± 4.54 vs. 23.2 ± 5.13 kg/m²; p = 0.0010) and higher WHR (0.909 ± 0.070 vs. 0.850 ± 0.081; p = 0.004). Serum 25(OH) D concentrations were below 30 ng/mL in 52.1% of patients with TB disease and in 90.5% of individuals without TB disease. Across all participants serum 25(OH) D concentrations were not significantly correlated with BMI (ρ = −0.119, p = 0.208) or WHR (ρ = 0.083, p = 0.380). Multivariable linear regression identified TB disease status (β = 5.53 ng/mL, p = 0.025) and age (β = 0.235, p = 0.0002) as significant independent determinants of higher 25(OH) D levels, after adjustment for anthropometric indices. Serum 25(OH) D concentrations were significantly higher in patients with confirmed TB disease compared to participants without TB disease, contrary to the commonly published association between vitamin D deficiency and TB susceptibility. Nevertheless, inadequacy of serum 25(OH) D concentration was prevalent in both groups. Patients with TB disease demonstrated significantly lower BMI and higher WHR, compared to those without TB disease, indicating a distinct anthropometric profile between the groups. However, the lack of significant correlations between 25(OH) D concentration and either anthropometric measure suggests no clear relationship between vitamin D status and BMI or WHR in this cohort. These findings highlight the vitamin D inadequacy and the distinct anthropometric profile among participants with TB disease, suggesting that relationship between serum 25(OH) D concentration, adiposity, and TB may vary across populations.

## Introduction

Prior evidence suggests that serum 25-hydroxyvitamin D [25(OH) D] may play a role in immune regulation [1, 2, 3] and has been investigated for its potential relevance to tuberculosis (TB) [2, 4, 5], although clinical findings remain inconsistent. Numerous studies have indicated that serum 25(OH) D functions as a powerful immunomodulator of the innate immune system, serving as a cofactor in enhancing anti-mycobacterial activity and several observations have suggested a connection between TB and vitamin D deficiency [3, 4].

TB is a contagious disease caused by the bacterium *Mycobacterium tuberculosis* (MTB), primarily affecting the respiratory system and ranking among the top ten causes of death globally [5, 37]. Although Sri Lanka is considered a low-burden country with approximately 8,000 to 9,500 TB cases reported annually, the ongoing economic crisis and global health funding cutbacks may severely impact the nation’s public health system [6]. In a 2018 cross-sectional study of 999 community-dwelling older adults in Sri Lanka (mean age 70.8 years), malnutrition was observed in 12.5%, a risk of malnutrition in 52.4%, and good nutritional status in 35.1% of participants [7]. Extensive research has demonstrated that malnutrition can lead to secondary immunodeficiency, heightening vulnerability to infections [8]. Poor nutrition significantly contributes to the risk and progression of diseases such as TB [9]. Patients with TB often experience loss of appetite, impaired nutrient and micronutrient absorption, and metabolic changes that result in wasting [10]. Additionally, malnourished patients with TB disease tend to have slower recovery rates and face higher mortality compared to those who are well-nourished [9, 11].

Moreover, recent studies indicate that vitamin D deficiency is significantly associated with insulin resistance, metabolic syndrome, and related cardiometabolic disorders. Vitamin D plays a key role in glucose and insulin metabolism [12]. Additionally, a low body mass index (BMI) represents a significant independent risk factor for developing TB disease, while overweight individuals exhibit a reduced incidence of the disease [9, 13]. Several studies have examined non-communicable disease (NCD) screening among patients with TB disease, primarily targeting diabetes. However, the prevalence of other common NCDs and associated risk factors in this population remains underexplored. Failure to investigate NCD co- and multimorbidity in patients with TB disease could undermine the effectiveness of TB control programs [14].

While vitamin D deficiency and altered nutritional status, including undernutrition, are well-documented in patients with TB disease globally, data specific to Sri Lanka remain limited, with high undernutrition prevalence reported among TB cases but primarily focused on underweight rather than central obesity markers. No studies have systematically examined serum 25(OH) D concentration levels alongside BMI and central obesity indicators (e.g., waist circumference, waist-to-hip ratio (WHR)) in Sri Lankan patients with TB disease. This knowledge gap highlights the need to understand how serum 25(OH) D concentrations and anthropometric markers may influence TB susceptibility, progression or treatment outcomes in this population [15].

This comparative cross-sectional study aimed to measure serum 25(OH) D concentrations and explore its association with BMI and central obesity markers among patients with TB disease in Sri Lanka, and to generate preliminary data to inform larger analytical and prospective studies.

## Materials and methods

### Ethics statement

Ethical approval was obtained from the Ethical Review Committee of the University of Colombo. Written and oral information were provided to all eligible participants by trained health staff before written informed consent was obtained.

### Study setting and design

A comparative cross-sectional study was conducted at four healthcare facilities and one university in Sri Lanka: Teaching Hospital Kalutara; Teaching Hospital Kalubowila; the Chest Hospital, Welisara; the University Hospital of General Sir John Kotelawala Defence University (UHKDU), Werahera; and General Sir John Kotelawala Defence University (KDU), Ratmalana. Study sites were selected based on patient volume, clinical specialisation, and accessibility. Teaching Hospital Kalutara and the Chest Hospital Welisara were selected due to their high pulmonary TB caseloads; the Chest Hospital Welisara serves as a dedicated chest disease facility with a large concentration of TB cases. Teaching Hospital Kalubowila and UHKDU were selected as established healthcare facilities serving diverse patient populations in the Western Province and based on geographic proximity. KDU, Ratmalana was selected as the primary site for non-TB control recruitment due to its accessibility and the availability of a suitable healthy volunteer population. Patients undergoing treatment for pulmonary TB disease between 2018 and 2023 were recruited from Teaching Hospital Kalutara, Teaching Hospital Kalubowila, the Chest Hospital Welisara, and UHKDU. Participants without TB disease were recruited from UHKDU and KDU. The sample size was determined based on feasibility of recruitment.

### Participant recruitment and eligibility criteria

Participants were recruited based on predefined inclusion and exclusion criteria. Inclusion criteria for the patients with TB disease included adults (aged 18–65 years) of either gender who provided informed consent and were admitted with a confirmed diagnosis of pulmonary TB disease, either as new or relapsed cases. Exclusion criteria for patients with TB disease included pregnant and lactating women, individuals currently receiving oral nutritional supplements or other medications that could affect nutritional status, and patients diagnosed with co-infections such as HIV.

Inclusion criteria for participants without TB disease included adults (aged 18-65 years) of either gender who provided informed consent and had no history of TB disease. Exclusion criteria included individuals currently receiving oral nutritional supplements or other medications that could affect nutritional status, and pregnant or lactating women.

This study was conducted between June 2023 and July 2025 and received ethical approval from the Ethics Review Committee, Faculty of Medicine, University of Colombo. Written informed consent was obtained from all participants in their preferred language prior to data collection. All procedures were performed in accordance with the Declaration of Helsinki.

### Data collection and measurements

Following informed consent, demographic data, including age, gender, type of TB disease diagnosis (new or relapsed), education level, ethnicity, and occupation, were recorded using a structured questionnaire.

Anthropometric assessments were conducted according to standard procedures. Body weight was measured to the nearest 0.1 kg using an electronic digital scale, with participants standing without shoes. Height was measured using a stadiometer to the nearest 0.1 cm, with participants standing upright in a standardized posture. Waist circumference was measured in the standing position, with an inelastic tape placed around the hipbones, ensuring that the tape was snug around the waist. BMI was calculated as weight in kilograms divided by height in meters squared (kg/m²). Participants were then classified into nutritional categories using WHO-recommended BMI cut-offs for Asia-Pacific populations (below 18.5 kg/m²: underweight; 18.5 to 22.9 kg/m²: normal; 23–24.9 kg/m²: overweight; ≥25.0 kg/m²: obese). Central obesity was defined as waist circumference (WC) ≥90 cm (men) and ≥80 cm (women). Participants were then classified into categories using WHO-recommended WHR cut-offs for Asia-Pacific populations (WHR) >0.85 (women) and >0.90 (men).

Venous blood samples were collected from each participant and sent to a certified laboratory for analysis under standard protocols. Serum 25(OH)D was analyzed at the University of Sri Jayewardenepura using the LIAISON 25 OH Vitamin D TOTAL assay, which operates on a chemiluminescent immunoassay (LIAISON 25-OH Vitamin D TOTAL, DiaSorin Inc, Stillwater, Minnesota, USA). Serum 25(OH)D levels <20.0 ng/mL were used to define vitamin D deficiency, 20.0–29.9 ng/mL to define vitamin D insufficiency and ≥30.0 ng/mL to define vitamin D sufficiency, as recommended by the Endocrine Society for Health [16,17] and the Epidemiology Unit, Ministry of Health, Nutrition & Indigenous Medicine, Sri Lanka [18].

### Statistical analysis

Statistical analyses were performed using R version 4.4.1 [19]. Continuous variables were summarized with means ± standard deviations (SD) for approximately normal distributions or medians (interquartile ranges) where appropriate; normality was assessed via Shapiro-Wilk tests. Categorical variables were described using frequencies and percentages. Group comparisons for continuous outcomes (serum 25(OH) D concentration, BMI, WHR) between patients with TB disease and non-TB participants, as well as gender-stratified comparisons within the TB cohort, employed Welch’s t-test for normally distributed variables or the Wilcoxon rank-sum test for non-normally distributed variables.

Bivariate associations between serum 25(OH) D concentration and anthropometric measures (BMI, WHR) were evaluated using Spearman’s rank correlation coefficients due to non-normality of BMI and WHR. A multiple linear regression model assessed independent predictors of serum 25(OH) D concentration, with vitamin D (ng/mL) as the outcome and BMI, WHR, disease group (TB vs. non-TB), age, and gender as covariates; model fit was evaluated using F-statistic, adjusted R², and residual standard error.

Statistical significance was set at p < 0.05 (two-tailed) without multiplicity adjustment due to the exploratory pilot nature. Effect sizes, 95% confidence intervals, and exact p-values were reported where applicable; no imputation was performed for missing data.

## Results

### Participants characteristics

A total of 115 participants were included in the analysis, comprising 94 patients with confirmed TB disease and 21 participants without TB disease. Baseline demographic and anthropometric characteristics are presented in **Table 1** and **Table 2**. Anthropometric indices also differed significantly between groups. BMI was not normally distributed in either group (Shapiro-Wilk: non-TB p = 0.009, TB p = 0.0001), therefore the Wilcoxon rank-sum test was applied. Patients with TB disease had a significantly lower BMI compared to the non-TB group, with a median BMI of 19.94 kg/m^2^ (IQR 17.26-22.50), versus 22.48 kg/m^2^ (IQR 19.72-24.49) in the non-TB group. This difference was statistically significant (p = 0.0102, Wilcoxon rank-sum test). (**Fig 1B**). However, the two groups also differed significantly in age (median 50 years in patients with TB disease vs. 34 years in non-TB group, p = 0.002), which may have contributed to the observed differences in BMI, as age-related changes in body composition are well documented. Similarly, WHR was not normally distributed in at least one group (TB Shapiro-Wilk: p = 1.68 x 10^-8^), and the Wilcoxon rank-sum test revealed a significant higher WHR among patients with TB disease compared to the non-TB group (median 0.91, IQR 0.88-0.94 vs. 0.86, IQR 0.79-0.92, p = 0.0036), indicating greater central adiposity among patients with TB disease. (**Fig 1C**).

**Fig 1.**
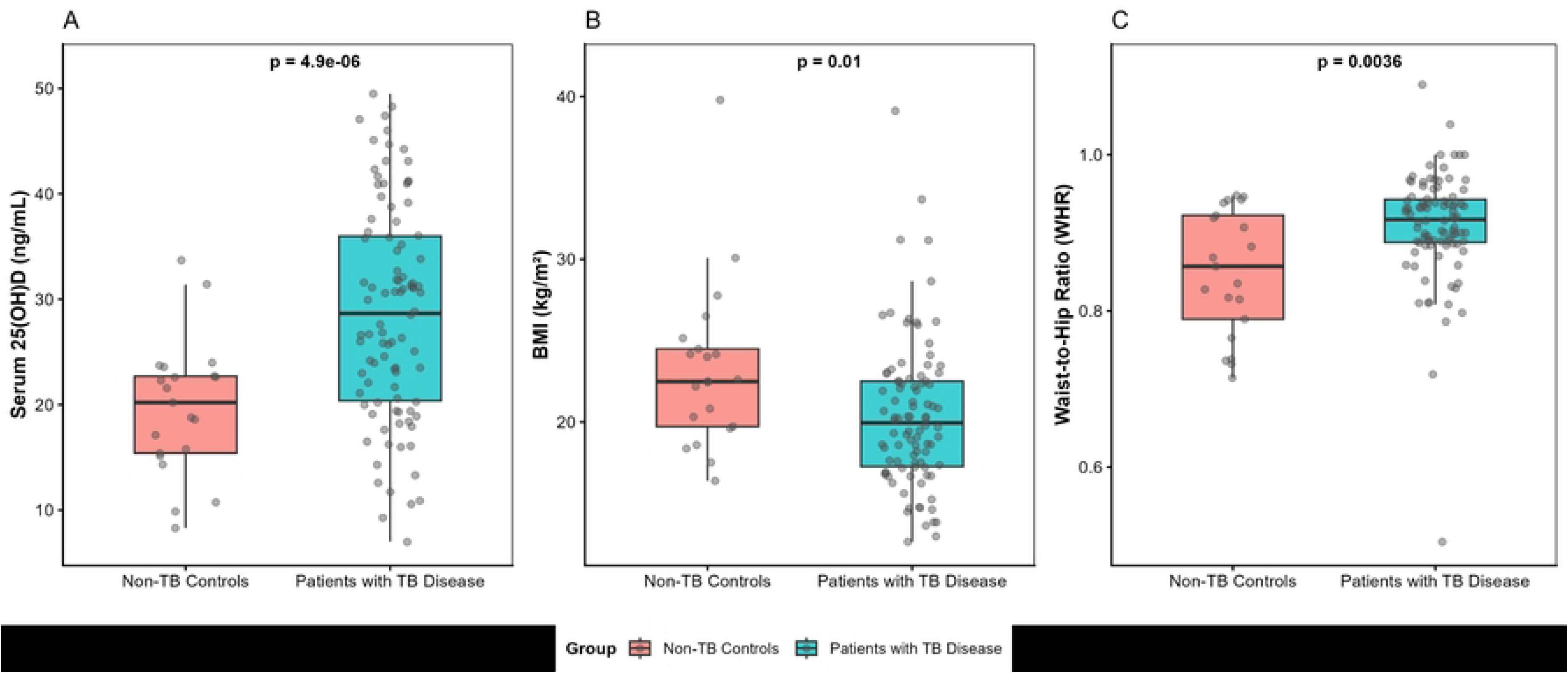
Distribution of serum 25(OH) D concentrations, BMI and WHR in patients with TB and non-TB groups. Boxplot showing the distribution of (A) serum 25(OH) D concentrations, (B) body mass index (BMI), and (C) waist-to-hip ratio (WHR) between patients confirmed with TB disease (Blue/Teal) and non-TB group (red/salmon). Boxes represent the interquartile range (IQR), horizontal lines represent medians, and whiskers indicate 1.5 × IQR. Individual data points represent participants. Statistical comparisons were performed using Welch’s t-test for 25(OH) D (p=4.89 x 10^-6^) and the Wilcoxon rank-sum test for BMI (p=0.0102) and WHR (p=0.0036). TB: Tuberculosis; 25(OH) D: 25-hydroxyvitamin D; BMI: body mass index; WHR: waist-to-hip ratio.

**Table 1.** Baseline characteristics of patients with TB disease and non-TB participants.

| **Variable** | **Non-TB group** | **TB disease group** | **p-value** |
|---|---|---|---|
| Count (n) | 21 | 94 |  |
| Age (years), Median (IQR) | 34 (30.00-45.00) | 50 (42.00-60.75) | 0.0021 |
| BMI **(**kg/m<sup>2</sup>), Median (IQR) | 22.48 (19.72-24.49) | 19.94 (17.26-22.50) | 0.0102 |
| WHR, Median (IQR) | 0.86 (0.79-0.92) | 0.91(0.88-0.94) | 0.0036 |

Descriptive statistics for age, BMI, and WHR among patients with TB disease (n = 94) and non-TB group (n=21).
n = number of participants in category, IQR: interquartile range, BMI: body mass index, WHR: waist-to-hip ratio

**Table 2.** Distribution of BMI, WC and WHR among patients with TB disease and non-TB participants.

| **Variable** | **Non-TB group (n=21)** | **TB disease group (n=94)** |
|---|---|---|
| BMI (kg/m<sup>2</sup>) |  |  |
| Underweight (<18.5) | 3 (14.3%) | 33 (35.1%) |
| Normal (18.5 - 22.9) | 9 (42.9%) | 40 (42.6%) |
| Overweight (23 - 24.9) | 4 (19%) | 9 (9.6%) |
| Obese (≥25.0) | 5 (23.8%) | 12 (12.8%) |
| WC (cm) |  |  |
| Normal |  |  |
| Men (<90) | 6 (28.6%) | 63 (67%) |
| Women (<80) | 10 (47.6%) | 13 (13.8%) |
| Risk |  |  |
| Men (≥90) | 2 (9.5%) | 6 (6.4%) |
| Women (≥80) | 3 (14.3%) | 12 (12.8%) |
| WHR |  |  |
| Normal |  |  |
| Men (<0.90) | 2 (9.5%) | 23 (24.5%) |
| Women (<0.85) | 10 (47.6%) | 5 (5.3%) |
| Risk |  |  |
| Men (>0.90) | 6 (28.6%) | 46 (48.9%) |
| Women (>0.85) | 3 (14.3%) | 20 (21.3%) |

All values expressed as n (%) unless otherwise stated. n = number of participants in category, BMI: body mass index, WC: waist circumference, WHR: waist-to-hip ratio

### Distribution of serum 25(OH) D concentrations

Serum 25(OH) D concentrations were approximately normally distributed across the entire sample (Shapiro-Wilk test: p = 0.498 for non-TB group, p = 0.212 for patients with TB disease) (**S1 Fig**). Overall, serum 25(OH) D concentrations ranged from deficient to sufficient status, with 31 (26.9%) participants classified as deficient (<20.0 ng/mL), 37 (32.2%) as insufficient (20.0-29.9 ng/mL), and 47 (40.9%) as sufficient (≥30.0 ng/mL) (**Table 3**).

**Table 3.** Serum 25(OH) D concentrations and vitamin D status.

| **Variable** | **All (n=115)** | **Non-TB group (n=21)** | **Patients with TB disease (n=94)** |
|---|---|---|---|
| Serum 25(OH) D concentration (ng/mL), Median (IQR) |  | 20.2 (15.40-22.70) | 28.7 (20.38-35.98) |
| Vitamin D Deficient (%) | 31(26.9) | 10 (47.6) | 21 (22.3) |
| Vitamin D Insufficient (%) | 37 (32.2) | 9 (42.9) | 28 (29.8) |
| Vitamin D Sufficient (%) | 47 (40.9) | 2 (9.5) | 45 (47.9) |
| p-value | 4.89 x 10<sup>-6</sup> |  |  |

Vitamin D deficient: 25(OH) D: < 20.0 ng/mL, Vitamin D insufficient: 25(OH) D: 20.0-29.9 ng/mL, Vitamin D sufficient: 25(OH) D: ≥ 30.0 ng/mL, n number of patients in each category. All values expressed as n (%) unless otherwise stated. p-values of ≤ 0.05 were considered statistically significant.

Patients with TB disease demonstrated significantly higher serum 25(OH) D concentration (Median 28.7 ng/mL, IQR 20.38-35.98) compared with non-TB group (Median 20.2 ng/mL, IQR 15.40-22.70, p=4.89 x 10^-6^, Welch’s t-test) (**Fig 1A**). Additionally, serum 25(OH) D concentration showed greater variability in the patients with TB disease than in non-TB group.

In the patients with TB disease, 21 participants (22.3%) were deficient, 28 (29.8%) were insufficient, and 45 (47.9%) were sufficient. In the non-TB group, 10 participants (47.6%) were deficient, 9 (42.9%) were insufficient, and only 2 (9.5%) were sufficient. Thus, the combination of vitamin D deficiency and insufficiency was more prevalent than sufficiency in both groups (52.1% versus 47.9% in the patients with TB disease group, and 90.5% versus 9.5% in the non-TB group).

### Correlation between serum 25(OH) D concentrations and anthropometric measures

The serum 25(OH) D concentrations were examined to see the association with BMI or WHR using Spearman’s correlation, given the non-normality of BMI and WHR data. Serum 25(OH) D concentration did not correlate with BMI (ρ = −0.119, p = 0.204), (**Fig 2A**) or with WHR (ρ = 0.083, p = 0.380) indicating that these associations are not statistically significant (**Fig 2B**).

**Fig 2.**
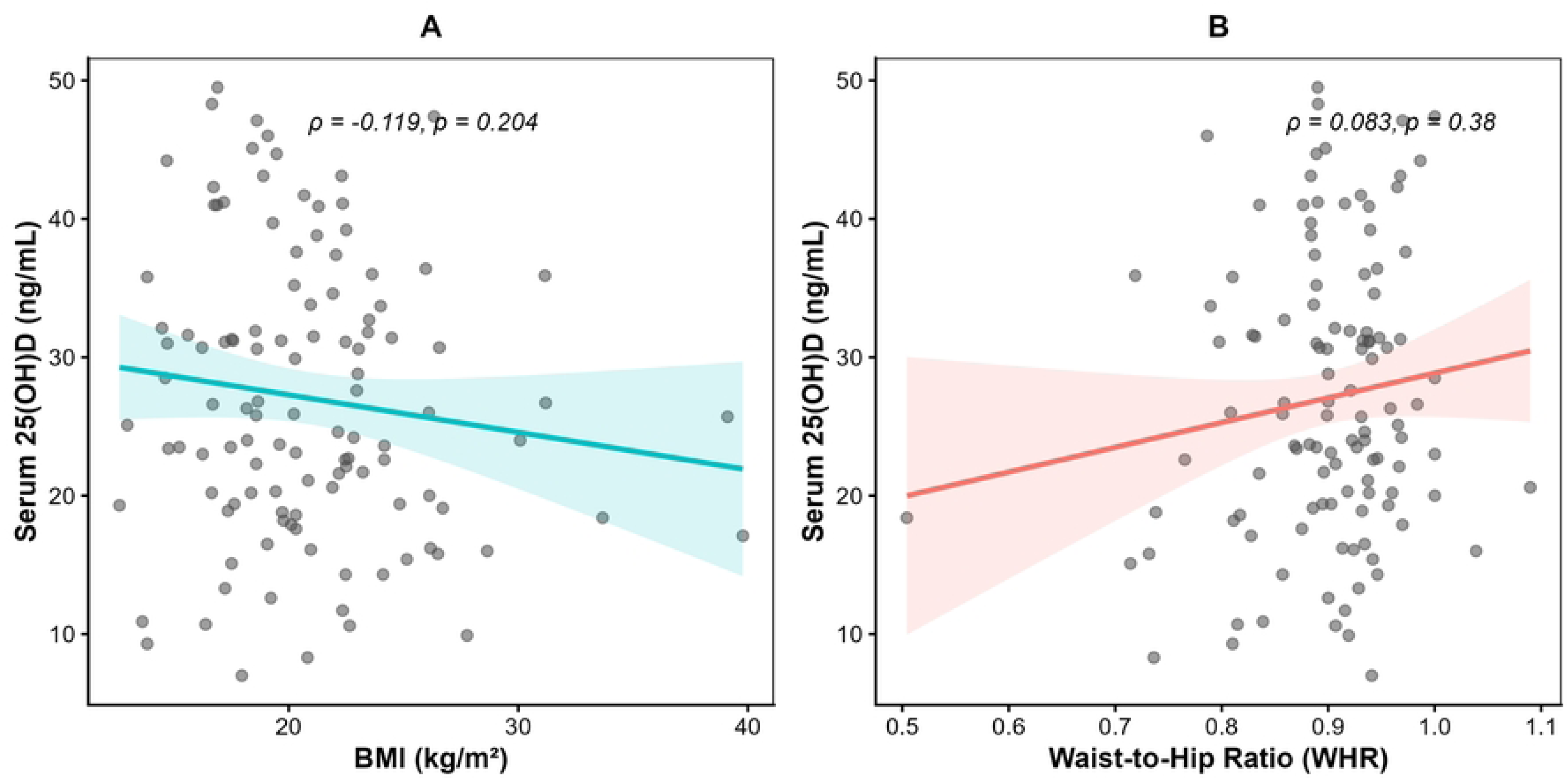
Correlation between serum 25(OH) D concentrations and anthropometric measures. Scatter plot illustrating the relationship between serum 25(OH) D concentrations and (A) BMI and (B) WHR. Fitted linear regression line with 95% confidence bands are shown. Spearman correlation coefficients and p-values are indicated on each panel. BMI (ρ = −0.119, p = 0.204) and WHR (ρ = 0.083, p = 0.380). Neither association was statistically significant. BMI: body mass index; WHR: waist-to-hip ratio; 25(OH) D: 25-hydroxyvitamin D.

A Spearman correlation matrix (**S4 Fig**) summarized pairwise associations among serum 25(OH) D concentration, BMI, WHR and age across all participants confirming that correlations were weak and non-significant across all variables. As no strong or statistically significant correlation were observed between serum 25(OH) D concentration and anthropometric measures, subsequent analyses focused on group-wise and gender-specific comparisons of central obesity indicators.

### Multivariable regression analysis

To determine which factors, if any, independently predict serum 25(OH) D concentration, a multiple linear regression model was constructed including age, BMI, WHR, disease group (TB vs non-TB) and gender. The overall linear model was statistically significant (F = 7.437, p = 4.9 x 10^-6^) and explained 25.4% of the variance in serum 25(OH) D concentration (R^2^ = 0.254).

After adjustment for all covariates, two variables emerged as significant predictors: disease group and age. Specifically, patients with TB disease had significantly higher serum 25(OH) D concentration than non-TB group by an estimated 5.53 ng/mL (β = 5.53, p = 0.025). Age was also a significant positive predictor of serum 25(OH) D concentration (β = 0.235, p = 0.0002), suggesting that serum 25(OH) D concentration increased with age independent of group status. In contrast, gender (β = 2.85, p = 0.170), BMI (β = −0.132, p = 0.486) and WHR (β = −7.22, p = 0.567) were not significant independent predictors of serum 25(OH) D concentration after adjustment.

### Gender-specific differences in anthropometric measures among patients with TB disease

Among patients with TB disease, gender-specific differences were examined for anthropometric and biochemical parameters. Overall, female patients with TB disease exhibited a significantly higher mean BMI (22.0 ± 5.76 kg/m^2^) compared with males (19.8 ± 3.91 kg/m^2^, Wilcoxon rank-sum test, p=0.049).

In contrast, WHR differed significantly between genders, with male patients with TB disease showing a higher WHR (0.920 ± 0.060) than female patients with TB disease (0.880 ± 0.089) (W = 582.5, p = 0.017), indicating greater central adiposity among males (**Fig 3**). However, male patients with TB disease were significantly older than female patients with patients with TB disease (median 53 years, IQR 20 vs. median 48 years, IQR 25, p = 0.030), which may have confounded the observed gender differences in BMI and WHR, as age-related changes in body composition are well documented.

**Fig 3.**
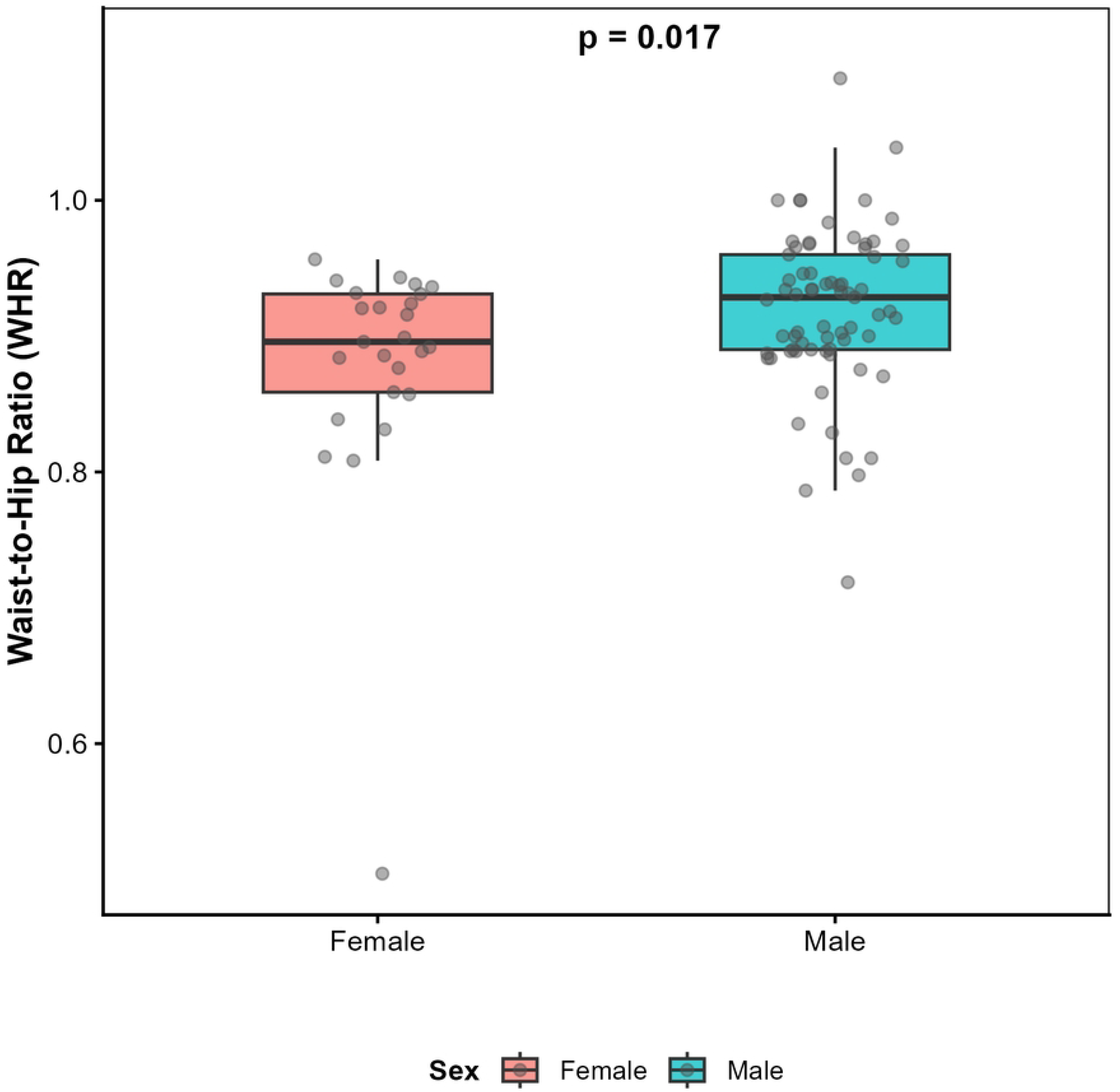
Boxplot of WHR in patients with TB (male vs female). Boxplot showing the distribution of WHR stratified by gender among patients with TB disease. Boxes represent the interquartile range (IQR), horizontal lines represent medians, and whiskers indicate 1.5 × IQR. Individual data points represent participants. Statistical comparison was performed using the Wilcoxon rank-sum test (p = 0.017).TB: Tuberculosis; WHR: waist-to-hip ratio.

There was no significant difference in serum 25(OH) D concentration in male patients with TB disease (29.8 ± 10.4 ng/mL) compared with female patients with TB disease (25.7 ± 9.28 ng/mL, p=0.116).

## Discussion

Our findings add to the growing body of evidence suggesting that lower serum 25(OH) D concentration are not consistently associated with TB [20, 34, 35]. In the present study, patients with TB disease exhibited significantly higher median serum 25(OH) D concentration with larger variability across the patients compared to the non-TB group. Patients with TB also had lower BMI and higher WHR. Notable, median serum 25(OH) D concentration for both the groups were above the threshold for vitamin D deficiency but still below the cut-off for optimum serum 25(OH) D concentration. In addition, the majority of both patients with TB disease and participants without TB disease had inadequate serum 25(OH) D concentration as 52.1% and 90.5% respectively. Thus, this study was unable to verify the claim reported by some previous studies [4, 36], that vitamin D deficiency is linked to a significantly increased risk of TB disease. However, these findings highlight that vitamin D inadequacy is a widespread issue in this population, and it could contribute to increased susceptibility to infectious diseases such as TB as previously reported [4, 36]. Moreover, these counterintuitive findings contrast with previous evidence linking vitamin D deficiency to TB disease [4, 36], where levels are often lower in patients with TB disease than non-TB group, potentially due to sequestration by immune activation or reduced synthesis. Growing recognition of the role of vitamin D in immunity is provided by extensive *in vitro* evidence, yet *in vivo* studies on its association with TB have produced inconsistent results [14, 20]. Most subsequent research has shown cases with TB disease with reduced serum 25(OH) D concentration and higher deficiency prevalence compared to non-TB group [21]; however, several studies in sub-Saharan Africa, Birmingham (UK), Mwanza (Tanzania), Malawi, and London populations showed conflicting or different results [22]. These differences likely arise from variations in adjusted confounders, vitamin D receptor polymorphisms, study designs and assay methods [23]. For example, vitamin D status typically assessed after TB diagnosis, preventing inferences about causality or directionality in any potential relationship.

Moreover, the optimal serum concentration threshold for 25(OH) D continues to be a subject of scientific debate. There is no universally accepted definition for adequate or deficient vitamin D status. This lack of consensus presents a broader methodological challenge, as classification depends heavily on the analytical methods employed and the specific health outcomes being examined. At present, definitions of vitamin D deficiency are largely based on laboratory assay parameters rather than standardized clinical thresholds [24].

Several professional organizations have proposed threshold values for serum 25(OH) D as an indicator of vitamin D deficiency, particularly in relation to bone health. The U.S. National Institutes of Health (NIH) recommend a concentration of 20 ng/mL as sufficient for maintaining health, whereas the Endocrine Society suggests a higher threshold of ≥30 ng/mL [24]. However, most researchers define vitamin D deficiency as a serum or plasma 25(OH) D concentration below 75 nmol/L (30 ng/mL). Concentrations falling below 25–30 nmol/L (10– 12 ng/mL) are associated with a markedly increased risk of osteomalacia and nutritional rickets and are therefore classified as indicative of severe vitamin D deficiency [25]. The NIH further distinguishes between levels below 12 ng/mL—associated with an increased risk of rickets in children and osteomalacia in adults—and concentrations between 12 ng/mL and 20 ng/mL, which are regarded as suboptimal for bone and general health. These differing guidelines highlight the ongoing uncertainty surrounding the definition of vitamin D deficiency [24].

Furthermore, recent studies on vitamin D guidelines found that there is not enough clinical evidence to set a specific serum 25(OH) D threshold associated with defined health benefits across studied populations [26]. Current guidance no longer supports a universal target serum 25(OH) D concentration for vitamin D sufficiency. Instead, vitamin D status should be interpreted in clinical and population context, as factors such as obesity and skin pigmentation may influence circulating 25(OH) D levels. In our cohort, these considerations are relevant when interpreting the observed serum 25(OH) D concentrations [26].

TB disease itself may be influenced by factors such as sun exposure, dietary intake, or supplementation patterns, which may vary by setting while treatment with drugs like isoniazid and rifampicin can directly lower serum 25(OH) D levels [27]. The elevated serum 25(OH) D levels in this Sri Lankan cohort may reflect local factors such as greater sunlight exposure, dietary differences, or genetic variations in vitamin D metabolism influencing TB host response.

Anthropometric results highlighted expected TB-associated underweight, consistent with undernutrition as a TB risk factor and consequence of catabolism during infection. However, the two groups differed significantly in age (median 50 years in patients with TB disease vs. 34 years in non-TB group, p = 0.002), which may have contributed to the observed BMI differences, as age-related changes in body composition are well documented. Male patients with TB disease showed higher central obesity (WHR 0.920 vs. 0.880 in females, p=0.017), alongside marginally higher but non-significantly different serum 25(OH) D concentrations (29.8 vs. 25.7 ng/mL, p=0.116), which may reflect gender differences in fat distribution and sun exposure behaviors. Central adiposity is a concern, as it is associated with metabolic dysregulation, systematic inflammation, and increased risk of similar health conditions such as insulin resistance and cardiovascular disease, which may further complicate TB management and recovery [28, 29].

After adjustment for all covariates, only TB disease status (β = 5.53 ng/mL, p = 0.025) and age (β = 0.235 ng/mL, p = 0.0002) emerged as significant independent predictors of higher serum 25(OH) D levels. BMI β = −0.132, p = 0.486), WHR (β = −7.22, p = 0.567) and gender (β = 2.85, p = 0.170) remained non-significant, emphasizing negligible direct effects of central obesity on vitamin D after covariate adjustment. Moreover, the coexistence of relatively lower BMI but higher WHR in male patients with TB disease highlights the limitation of relying only on BMI to assess nutritional risk when central fat accumulation is present, emphasizing the value of incorporating WHR or other measures of body fat distribution in nutritional assessment of patients with TB disease [30, 31]. However, the reasons underlying this gender-specific association remain unclear. Previous research suggests that gender differences in subcutaneous fat distribution may make females more susceptible to vitamin D insufficiency than males [32]. Consequently, an association between higher serum 25(OH) D levels and TB may be more readily detectable in males [4]. Nonetheless, further studies in diverse populations are needed to confirm this observation.

The strengths of this comparative cross-sectional study include simultaneous assessment of vitamin D, BMI, and central obesity markers in a Sri Lankan population with TB disease which has not been studied previously. However, this study is subject to several limitations, including a moderate sample size (n=115 with 94 patients with TB disease and 21 non-TB cases) and recruitment from a limited geographic area, which may restrict the generalizability of the findings. In addition, the cross-sectional nature of the data prevents inference of causality or temporal relationships [33]. Some remaining confounding effects may still be present, as relevant factors such as dietary intake, sunlight exposure, stage of TB treatment, and other medical conditions (e.g. diabetes) may contribute. Furthermore, the significant age difference between patients with TB disease and participants without TB disease (p = 0.002), as well as between male and female patients with TB disease (p = 0.030), represents an important confounding factor that could not be fully controlled for given study design and sample size. Future studies should aim to match groups by age or employ age-adjusted analyses to better isolate the independent effects of TB disease status and gender on vitamin D and anthropometric outcomes.

## Conclusion

This study shows that TB disease is associated with distinct anthropometric and biochemical profiles, characterised by significantly lower BMI and higher WHR compared with non-TB group, indicating a dual burden of undernutrition and central obesity among patients with TB disease. However, serum 25(OH) D concentrations were significantly higher in patients with TB disease than in non-TB group, with TB disease status and age emerging as independent predictors of vitamin D levels in multivariable analysis, while BMI, WHR showed no independent associations. The findings suggest that TB is linked to altered nutritional and metabolic status that is not adequately identified by BMI alone. However, the findings of this study differ from some previously reported associations between serum vitamin D status and TB, as both patients with TB disease (52.1%) and non-TB groups (90.5%) showed a high prevalence of vitamin D deficiency and vitamin D insufficiency. Overall, this study highlights that vitamin D inadequacy is a widespread issue in this population and given its well-established role in immune function, it could contribute to increased susceptibility to infectious diseases such as TB. Further longitudinal, multicentre studies are warranted to clarify the chronological relationships, underlying mechanisms, and clinical implications of vitamin D status and body composition in TB progression and recovery.

## Supporting information

**S1 Fig. Histogram of serum 25(OH) D concentrations among all participants** Histogram displaying the distribution of vitamin D levels in the total sample (n = 115). Bin width = 5 ng/mL. Shapiro-Wilk normality test indicated approximately normal distribution in both non-TB controls (W = 0.959, p = 0.498) and patients with TB disease (W = 0.982, p = 0.212). 25(OH) D: 25-hydroxyvitamin D.

**S2 Fig. Spearman correlation matrix for serum 25(OH) D, BMI, and WHR.** Heat map showing pairwise Spearman correlation coefficients (ρ) among serum 25(OH)D concentrations, BMI, WHR and age across all participants (n = 115). Red indicates positive correlation, blue indicates negative correlation; colour intensity reflects the strength of association. Correlation coefficients are displayed within each cell. Correlation coefficients between serum 25(OH) D and anthropometric measures were weak and non-significant: BMI (ρ = −0.119, p = 0.204), WHR (ρ = 0.083, p = 0.380). A moderate positive correlation was observed between serum 25(OH) D and age (ρ = 0.44). BMI: body mass index; WHR: waist-to-hip ratio; 25(OH): 25-hydroxyvitamin D.

## Data Availability

All relevant data underlying the findings of this study are provided in the supporting information files, including the accompanying Excel data sheet.

## Acknowledgements

We are grateful to the volunteers and patients who participated in this study from all sites.

## Author contributions

**Conceptualization:** ADDS, SAVM, GRNNW **Formal analysis:** DKR, ADDS, NMAIN, GRNNW **Funding acquisition:** ADDS, SAVM, CLA, BP **Investigation:** GRNNW, ADDS, AK, TMYRI, DDS, GDHMG, DGPK, NLAD, TIW, SW, GBLS, DG, MAB **Supervision:** ADDS, SAVM, GRNNW **Writing– original draft:** NMAIN, DKR, ADDS, SAVM, GRNNW **Writing– review & editing:** ADDS, SAVM, GRNNW, NMAIN, DKR

## Abbreviations

BMI: body mass index
MTB: Mycobacterium tuberculosis
NCD: non-communicable disease
TB: Tuberculosis
WHR: waist-to-hip ratio

